# Socioeconomic inequalities in Child Functional difficulty among children under five in Bangladesh: a decomposition analysis using MICS data 2025

**DOI:** 10.64898/2026.12.15.26370503

**Authors:** Ummay Ayesha, Aslam Hossain, Sonali Akter, Yeasin Arafat

**Author notes:** **Emails:** Ummay Ayesha, **Md. Aslam Hossain :**, **Sonali Akter :**, **Md. Yeasin Arafat :**. **Correspondence to:** Md. Aslam Hossain, Health Research Group, Department of Statistics, University of Rajshahi, Rajshahi-6205, Bangladesh.

## Abstract

**Introduction:** Childhood functional difficulties represent a significant public health concern, adversely affecting their quality of life, and long-term productivity. This study aimed to examine factors associated with childhood functional difficulties and socio-economic inequalities in childhood functional difficulties among children aged 2-4 years in Bangladesh.

**Methods:** This cross-sectional study included 13,958 children who participated in the 2025 Multiple Indicator Cluster Survey in Bangladesh. We examined associations between child functional difficulties and potential explanatory variables using Chi-square tests and conducted survey-weighted regression analyses to identify factors associated with child functional difficulty. Concentration curves, indices, and decomposition techniques were also applied to explore socio-economic inequalities for child functional difficulties.

**Results:** The analysis included 13,958 children, with a mean age of 2.97years (SD = 0.82). The weighted prevalence of child functional difficulties was 1.58%. Survey-weighted regression indicated that children residing in the eastern region, being male, having stunting, having wasting, and obesity were associated with higher odds of child functional difficulty. Additionally, children with mild anemia were significantly less likely to have functional difficulties. The Erreygers concentration index (ECI) for the child functional difficulty was concentrated among poorer children (ECI=-0.0043). The Erreygers decomposition analysis showed that the included characteristics accounted for 10.88% of the observed socio-economic inequality of child functional difficulties, with wealth status (11.28%), elevated blood lead level (1.61%), maternal education (1.21%) accounting for the largest shares, while 89.12% % remained unexplained.

**Conclusions:** Approximately 1 in 50 Bangladeshi children aged 2–4 years experienced functional difficulties, influenced by nutritional status, and residential region factors. The government and development partners should take targeted initiatives to reduce childhood functional difficulties.

## Introduction

The first five years of life are an important period of early childhood, during which children experience rapid growth and development, particularly in brain development [1] . During this period, the development of neural connections supports the acquisition of cognitive, motor, language, and socio-emotional skills, which are essential for children’s overall developmental progress [2] [3]. Although under-five mortality has declined in low- and middle-income countries, functional difficulties among children under five remain a growing concern [4]. Despite significant global improvements in maternal and child health over the past two decades, progress in reducing functional difficulties among children has remained limited [5]. These limitations can influence children’s ability to participate in age-appropriate activities and achieve their developmental potential [3]. Broadly, functional difficulties include cognitive, sensory, physical, mental, intellectual, and developmental limitations, which may occur individually or in combination and affect children’s daily activities such as hearing, seeing, communicating, learning, and moving [6]. The UNICEF/Washington Group Child Functioning Module was developed to identify functional difficulties among children through standardized questions covering different domains of child functioning [7] [8]. Supporting children with functional difficulties to achieve their full potential is essential for advancing the Sustainable Development Goals (SDGs) by 2030, particularly those related to good health and well-being (Goal 3), and quality education (Goal 4) [1]. Functional difficulties are an important concern for children’s future development and remain a major public health issue worldwide, particularly in low- and middle-income countries. Globally, approximately 15% of the population experience disabilities, while more than 290 million children and adolescents experience functional difficulties, with over 94% living in low- and middle-income countries [9], [10]. In the United States, learning disabilities, speech or language impairments, intellectual disabilities, and emotional disabilities have been reported among 35%, 21%, 7%, and 5% of youth with disabilities, respectively [11] . Furthermore, approximately 66% of children in sub-Saharan Africa are at risk of not achieving their developmental potential, while only 57% of children in low- and middle-income countries reach their full developmental potential [2]. More than 95% of children at risk of functional difficulties live in low-income countries, where poverty, inadequate healthcare, and poor nutrition may increase their vulnerability [1]. A multicounty study using MICS data from 93,180 children aged 2–4 years in Nepal, Pakistan, and Afghanistan reported an overall functional difficulty prevalence of 8.7%. Country-specific prevalence was 5.5% in Nepal, 9.2% in Pakistan, and 12.3% in Afghanistan [12]. Similarly, research in poverty-stricken areas of China found that 39.7% of children aged 1–35 months experienced developmental delay in at least one developmental domain [13].

In Bangladesh, the prevalence of functional difficulties among children aged 2–9 years was estimated at 7%, while severe functional difficulties accounted for 2.2% [14]. A nationally representative study using Bangladesh MICS 2019 data reported that 2.8% of children under five years experienced functional difficulties, with learning and behavioural difficulties being the most frequently reported domains [15]. Another study found that functional difficulties affected approximately 3.3% of children aged 2–4 years in urban areas and 2.5% in rural areas, with maternal functional difficulty, undernutrition, and socioeconomic disadvantage identified as important associated factors [16].

Child functional difficulty has become an important public health concern due to its potential impact on children’s psychological well-being [17]. Functional difficulties in childhood can affect children’s physical, mental, and social well-being, while also placing additional challenges on their families and communities [18]. Children with functional difficulties may be more vulnerable to psychological problems, which can affect their quality of life and participation in family, school, and community activities [19], [20]. Furthermore, limitations in daily activities and reduced well-being may adversely affect their overall development. Functional difficulties may also increase children’s vulnerability to violence [21]. Several factors may be associated with functional difficulties among children, including child characteristics (age and sex), household socioeconomic status, parental characteristics (education and health status), and community-level factors (place of residence and geographical region [22][23][24] [25]. Socioeconomic inequalities in child functional difficulty refer to differences in the distribution of functional difficulties across socioeconomic groups, particularly between children from poorer and wealthier households. Socioeconomic inequalities may contribute to disparities in child functional difficulty, with children from poorer households experiencing a higher burden than those from wealthier households [26].

Previous studies in Bangladesh have examined the prevalence and associated factors of child functional difficulty, the relationship between maternal and child functional difficulties, and urban–rural differences in childhood functional difficulty [11] [16] [27] [28]. However, evidence remains limited regarding the socioeconomic distribution of child functional difficulty using the latest MICS 2025 data, particularly among under-five children. We did not find any previous studies that assessed socio-economic inequality in child functional difficulty utilization or examined the relative contribution of different factors to the observed inequality. Such evidence is important for evidence-based decision-making and for designing targeted programs and interventions, particularly in settings with limited resources. Additionally, Bangladesh is experiencing rapid economic and epidemiological transitions, with industrialization and urbanization contributing to widening socio-economic inequalities [29]. Therefore, this study was conducted to investigate the factors associated with functional difficulty and to measure socio-economic inequalities in functional difficulty among under-five children in Bangladesh.

## Materials and methods

### Study design and data source

We conducted a secondary analysis of data from the 2025 Bangladesh Multiple Indicator Cluster Survey (MICS), implemented by the Bangladesh Bureau of Statistics (BBS) in collaboration with the United Nations Children’s Fund (UNICEF). The survey aimed to provide population-based information on a wide range of maternal and child health and well-being indicators [30]. Data were collected between 24 February and 30 June 2025 using computer-assisted personal interviewing (CAPI), based on the 2022 Bangladesh Population and Housing Census. The survey employed a multistage, stratified probability sampling design. For geographical representation, each of the 64 districts was stratified by urban and rural areas, with Dhaka North City Corporation, Dhaka South City Corporation, and Chattogram City Corporation treated as additional strata. Following household mapping and listing, 20 households were systematically selected from each sampled enumeration area (EA). In total, 3,149 clusters (862 urban and 2,287 rural) and 62,980 households were selected nationwide. The survey included household, women’s, and children’s questionnaires, as well as a biomarker component covering children aged 2–4 years [31].

#### Study population

The “ch” dataset (children under five dataset) was used for this study, from which data on children aged 2–4 years were extracted, as information on functional difficulties was not collected for children under two years of age. Mothers or caregivers of children under five were interviewed to obtain child-related information. The data were weighted according to MICS guidelines. Information on childhood functional difficulties was available for 13,958 children aged 2–4 years. This study was conducted in accordance with the STROBE guidelines for cross-sectional studies [32].

#### Blood collection and biomarker assessment

Blood biomarkers were assessed as part of the Bangladesh MICS 2025 biomarker component. Children aged 12–59 months were eligible, with one child per household selected using the Kish grid in the computer-assisted interviewing system when multiple eligible children were present. Trained phlebotomists collected approximately 2 mL of venous blood under aseptic conditions using sterile, disposable equipment. Samples were stored in metal-free tubes and transported to the Immunobiology, Nutrition and Toxicology Laboratory at icddr,b, Dhaka, for analysis. The component was implemented with technical support from the Institute of Epidemiology, Disease Control and Research (IEDCR) and icddr,b [30].

#### Blood lead exposure assessment

Blood lead concentration was measured in whole blood using inductively coupled plasma mass spectrometry (ICP-MS). Blood specimens were digested with concentrated nitric acid and analysed using calibration and internal standards. Blanks were used to assess background contamination and carryover, while three levels of ClinChek control materials ensured analytical accuracy and precision. Blood lead concentration was reported in μg/dL and used as a biomarker of internal lead exposure [30]. In this study, blood lead concentration was analysed as both a continuous and categorical variable. Given its right-skewed distribution, natural logarithmic transformation was applied for continuous analyses.

#### Anthropometric and haemoglobin measurements

Anthropometric measurements were collected following standard MICS under-five survey procedures. Children’s weight and height/length were measured by trained field teams using standardized techniques. Weight-for-age (WAZ), height-for-age (HAZ), and weight-for-height (WHZ) z-scores were calculated according to the WHO Child Growth Standards [30]. In this study, all four indicators were included as continuous measures of child growth and nutritional status.

Haemoglobin concentration was measured in whole blood using the cyanmethemoglobin method. Whole blood was mixed with Drabkin’s solution for 30 minutes, and optical density was measured at 540 nm using a UV–Vis spectrophotometer. Haemoglobin concentration was calculated using a three-point calibration curve prepared with cyanmethemoglobin standards, while commercial quality-control blood was used to monitor analytical performance [33]. In this study, haemoglobin concentration (g/dL) was treated as a continuous variable.

#### Outcome variable

The outcome variable in this study was functional difficulty among children aged 2–4 years. The functional difficulties were assessed across eight domains. These domains included: seeing, hearing, walking, fine motor, being understood, speaking, learning, and playing. There were four response options for each of the first seven domains: no difficulty, some difficulty, a lot of difficulty and cannot do it at all. Suppose the mother or primary caregiver responded to “a lot of difficulty” or “cannot do it at all” to the questions for a domain. A child was considered to have a functional difficulty if difficulties were reported in at least one of the aforementioned domains [30] [34]. If a 2-4-year-old child had difficulty in at least one of these eight domains, the child had functional difficulty, the response variable of interest. Note that this outcome variable was binary and available in the dataset as cdisability (“has no functional difficulty”, “has functional difficulty). Responses regarding functional difficulties were dichotomized into two categories: “Yes” and “No.” “Yes” indicates that the child has functional difficulty, and “No” indicates that the child does not have any functional difficulty.

#### Explanatory variables

Based on the literature [28][16] [11] and cultural contexts, the following variables were hypothesized to be associated with the child functional difficulty and included in the analyses: sex (male, female), age years (2, 3, 4), mother’s education (pre-primary or none, primary, secondary, higher secondary), mother’s functional difficulty (no, yes), ethnicity of household head (Bengali, other), wealth index (poorest, second, middle, fourth, richest), residential area (urban, rural), geographical region (south, east, middle, north), stunting (no, yes), wasting (no, yes), obesity (no, yes), underweight (no, yes), anemia (hemoglobin level) (no, mild, moderate, severe), elevated blood lead level (no, yes).

The MICS household wealth index, based on assets, housing conditions and basic services, was categorised as poorest, second, middle, fourth and richest following MICS 2025 definitions (Bangladesh Bureau of Statistics (BBS), 2025). Child anthropometric measurements (height/length and weight) were used to calculate height-for-age (HAZ), weight-for-age (WAZ), and weight-for-height (WHZ) z-scores based on the WHO Child Growth Standards. Biologically implausible values were excluded according to the WHO flagging criteria. Stunting, underweight, and wasting were defined as HAZ, WAZ, and WHZ values below −2 standard deviations (SD), respectively [35]. Haemoglobin concentration was measured in g/dL and analysed as both a continuous variable and a categorical indicator of anaemia. Among children aged 12–59 months, any anaemia was defined as haemoglobin concentration below 11.0 g/dL; mild anaemia as 10.0-<11.0 g/dL, moderate anaemia as 7.0-<10.0 g/dL, and severe anaemia as <7.0 g/dL, following the classification used in the final analytical dataset and MICS reporting [30]. Blood lead level (BLL), measured in μg/dL, was the principal environmental exposure. BLL was examined as a continuous measure and elevated blood lead level was defined as ≥5 μg/dL, consistent with the country-specific MICS 2025 indicator [36].

### Statistical analysis

Data cleaning procedures were conducted before analysis, including the management of missing values and recoding variables as necessary. Respondents with missing values or incomplete information on the outcome and explanatory variables were not included. We weighted the sample using the individual weights of child (chweight) to ensure proper representation. The weighted prevalence of child functional difficulty (CFD) was calculated by considering respective weights for the unit of analysis. To account for the complex survey design (including clustering and stratification) and sampling weights, the ‘svyset’ command was utilized in STATA. The “svy” command was consequently used to obtain valid statistical inferences. Descriptive statistics were used to assess the prevalence of CFD among children. Pearson’s chi-square tests (bivariate analysis) were employed to analyze categorical variables for comparing the prevalence of CFD. Multivariable logistic regression analysis was performed to obtain the factors associated with the outcome variables (CFD). Only the significant variables in bivariate analysis were entered into the regression models. The underlying logistic regression model was:

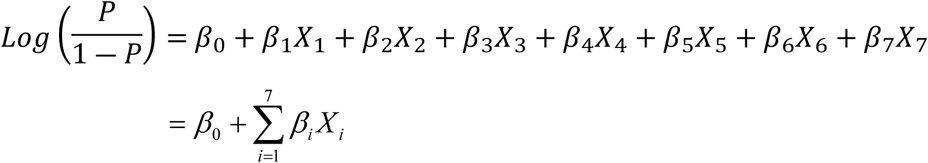

where, p= the probability of CFD (coded 1); 1-p= the probability of no CFD (coded 0)

*X* _1_ =s**ex**; *X* _2_ = **geographical region**; *X*_3_ = **stunting**; *X* _4_ = **wasting**; *X*_5_ = **obesity**; *X*_6_ = **underweight**; *X*_7_ = **anemia (hemoglobin level)**;

*β*_0_ = intercept term; *β_i_* =coefficient of independent variables (i=1, 2, 3,.....,7)

The parameter *β_i_* refers to the effect of *X_i_* on the log odds such that Y=0, controlling for the other explanatory variables. Subsequently, unadjusted and adjusted odds ratios (ORs) were calculated (with 95% confidence intervals) using logistic regression models to evaluate the associations between the independent variables and CFD. The final model was assessed for multicollinearity, and no multicollinearity was detected. All statistical tests were two-sided, with a significance level set at a p-value less than 0.05. All statistical analyses were completed using Stata v17.0.

### Inequality measurement

The wealth quintile was the primary metric used in MICS to assess the household’s economic status. The richest 20% are in the highest quintile, and the poorest 20% are in the lowest quintile. This wealth score was then utilized for the concentration index (CCI) computation and decomposition analysis. Concentration indices (CCIs) and concentration curves were used to examine socio-economic disparities in CFD. The relative CCI served as a summary measure, calculated as twice the area between the Concentration curve (CC) and a hypothetical line of perfect equality [37]. CCs were built by plotting the cumulative proportion of children, ranked by wealth index (poorest first), against the cumulative prevalence of CFD. Perfect equality is a 45-degree line through the origin. CFD is evenly distributed across wealth groups if the CC falls on the equality line. Poorer household children are more likely to CFD if the CC lies below 45 degrees. Mathematically, the CCI is the covariance between the prevalence of CFD and the fractional rank in the wealth distribution. CCI was calculated to assess the degree of wealth-related inequality. The calculation of CCI was done by using the “convenient covariance” formula described by O’Donnell et al. (24), as shown in Eq 1 below.

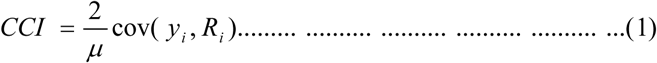

Where CCI=concentration index; *y_i_* =outcome variable (in this study, CFD); R=fractional rank of individual i in the socio-economic position distribution with i = 1 for the poorest and i = N for the richest; μ =mean of the outcome variable in the sample, and cov= covariance. For unbounded indicators, the CCI ranges from −1 to 1, whereas for bounded indicators, its range is between µ − 1 and 1 − µ. For binary outcome variables, the CCI range becomes narrower because the bounds of the CCI depend on the mean value of the outcome [38]. Given the bounded nature of binary outcome variables, Erreygers developed a modified concentration index, referred to as the Erreygers Concentration Index (ECI) [39]. In this study, the ECI was used along with its Standard Error (SE).

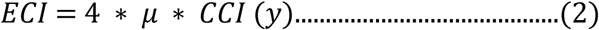

where ECI denotes the Erreygers concentration index, the generalized concentration index is represented by CCI (y), and µ is the mean value of the outcome health indicator (proportion of CFD in this case). Negative values of CFD suggest that CFD is more concentrated among poorer socio-economic groups, while positive values of CFD imply that CFD is more concentrated among the richer population. An ECI value of zero signifies that there is no socio-economic inequality in CFD. A CFD of 1 indicates that CFD is concentrated among the richest individuals. The larger the absolute value of CFD, the greater the extent of inequalities. The STATA commands conindex [40] and Lorenz [41] were used to compute the concentration index and generate the concentration curve, respectively.

### Decomposition of the concentration index

Decomposition analyses were presented in terms of elasticity, concentration index value, absolute contribution, and percentage contribution. We used a linear probability model (LPM) for the decomposition of the concentration index to approximate the linear relationship between the outcome and the explanatory variables because child functional difficulties were a binary outcome [42]. Erreygers’ decomposition analysis was used to quantify the contribution of each included factor to the observed wealth-related inequality in child functional difficulties [43]. Each contribution reflects both the association between child functional difficulties and the determinant and the degree of wealth-related inequality in that determinant. The outcome (y) was modeled using the following linear additive regression model [37]:

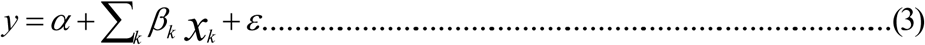

Where y = child functional difficulties, *χ_k_* =set of socio-economic and demographic characteristics associated with child functional difficulties, α = intercept, *β_k_* = coefficient associated with *χ_k_*. The residual term (ε) reflects the remaining socio-economic inequality in child functional difficulties that is not explained by the included variables *χ_k_* [44]. Given the relationship between y and χ in Eq. 3, the ECI for y (C) can be written as:

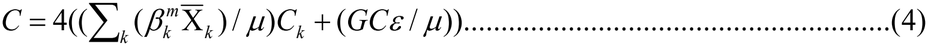

where X̄*_k_* is the mean values of the indicators included in the decomposition analysis ( *β_k_^m^* is the marginal effect evaluated at the sample means), *C_k_* is the concentration index for Χ*_k_*, and *GCε* is the generalized CCI of the error term ε [45].

Here, C consists of two components. First, the “explained” component represents the weighted contributions of the concentration indices of the explanatory variables. The explained component indicates the extent to which the included explanatory factors account for the observed inequality in CFDs. Second, a residual or “unexplained component indicates the portion of inequality in CFDs that cannot be explained by the selected explanatory factors across various socio-economic groups [43]. The contribution of each determinant to overall wealth related inequality is calculated as the product of the determinant’s elasticity and its concentration index. Elasticity represents the relative association of an explanatory variable with child functional difficulties. A negative elasticity indicates an inverse association with child functional difficulties, whereas a positive elasticity indicates a positive association [46].

### Ethics

The Bangladesh MICS 2025 was conducted by the Bangladesh Bureau of Statistics (BBS) in collaboration with UNICEF, following the ethical guidelines and procedures established for the survey. Verbal informed consent was obtained from each mother (married woman aged 15–49 years) before participation in the study. This study involved a secondary analysis of anonymized MICS 2025 data and did not involve direct contact, recruitment, or interaction with participants. The authors accessed the dataset on 10 October, 2026. The authors did not have access to personally identifiable participant information.

## Results

### Prevalence of child functional difficulty and participants’ characteristics

The weighted sample included 13,958 children aged 2 to 4 years, with a mean age of 2.97years (SD = 0.82). The distributions of child functional difficulties are shown in Table 1 by gender. The weighted overall prevalence of child functional difficulty was 1.58%, with a higher prevalence among boys (1.83%) than girls (1.31%). Learning (5.66%) and speaking (4.36%) difficulties were most prevalent, while seeing difficulty was least prevalent (0.56%). Table 2 shows that, the prevalence of child functional difficulty was higher among children living in the Eastern region (2.27%), and those experiencing stunting (2.52 %), wasting (2.89 %), obesity (9.53 %), underweight (2.36 %), and severe anaemia (2.07%). Additionally, bivariate analysis showed that sex, geographical region, stunting, wasting, obesity, underweight, and anemia were significantly associated with child functional difficulty.

**Table 1.** Prevalence of Functional Difficulties across Domains by Child Sex in Bangladesh (N = 13,958)

| **Functional Difficulty** | **Female, n (%)** | **Male, n (%)** | **All, n (%)** |
|---|---|---|---|
| Any | 88 (1.31) | 133 (1.83) | 221 (1.58) |
| Seeing | 33 (0.49) | 45 (0.62) | 78 (0.56) |
| Hearing | 58 (0.87) | 68 (0.94) | 126 (0.90) |
| Walking | 83 (1.26) | 113 (1.58) | 196 (1.42) |
| Fine motor | 92 (1.37) | 108 (1.49) | 200 (1.43) |
| Being Understood | 156 (2.33) | 229 (3.17) | 385 (2.76) |
| Speaking | 249 (3.70) | 360 (4.98) | 609 (4.36) |
| Learning | 331 (4.93) | 458 (6.33) | 789 (5.66) |
| Playing | 148 (2.20) | 200 (2.77) | 348 (2.49) |

**Table 2:** Determine the prevalence of child functional difficulty among children aged 2 to 4 years in Bangladesh.

| **Characteristics** | **Prevalence (95% CI)** | **χ2-value** | **p value** |
|---|---|---|---|
| **Sex** |  | **6.20** | **0.047** |
| Female | 1.31 (1.01-1.69) |  |  |
| Male | 1.83 (1.49-2.25) |  |  |
| **Age (years)** |  | **7.48** | **0.089** |
| 2 | 1.96 (1.53-2.50) |  |  |
| 3 | 1.46 (1.07-1.98) |  |  |
| 4 | 1.29 (0.95-1.74) |  |  |
| **Mother's Education level** |  | **3.55** | **0.477** |
| Pre-primary or none | 1.42 (0.78-2.55) |  |  |
| Primary | 1.91 (1.42-2.56) |  |  |
| Secondary | 1.59 (1.26-2.02) |  |  |
| Higher secondary | 1.30 (0.87-1.94) |  |  |
| **Mother's functional difficulty** |  | **4.69** | **0.116** |
| No | 1.55 (1.31-1.83) |  |  |
| Yes | 3.38 (1.26-8.74) |  |  |
| **Ethnicity of household head** |  | **0.17** | **0.464** |
| Bengali | 1.58 (1.35-1.86) |  |  |
| Other | 1.03 (0.32-3.25) |  |  |
| **Wealth index** |  | **3.92** | **0.639** |
| Poorest | 1.78 (1.32-2.39) |  |  |
| Second | 1.86 (1.36-2.55) |  |  |
| Middle | 1.49 (0.98-2.25) |  |  |
| Fourth | 1.43 (0.97-2.09) |  |  |
| Richest | 1.31 (0.85-2.02) |  |  |
| **Residential area** |  | **1.31** | **0.351** |
| Urban | 1.39 (1.01-1.91) |  |  |
| Rural | 1.66 (1.38-1.99) |  |  |
| **Geographical region** |  | **19.62** | **0.002** |
| South | 1.11 (0.78-1.59) |  |  |
| East | 2.27 (1.78-2.89) |  |  |
| Middle | 1.45 (1.05-2.01) |  |  |
| North | 1.17 (0.82-1.68) |  |  |
| **Stunting** |  | **38.92** | **<0.001** |
| No | 1.05 (0.82-1.34) |  |  |
| Yes | 2.52 (1.97-3.19) |  |  |
| **Wasting** |  | **32.86** | **<0.001** |
| No | 1.17 (0.96-1.44) |  |  |
| Yes | 2.89 (2.11-3.94) |  |  |
| **Obesity** |  | **25.10** | **<0.001** |
| No | 1.37 (1.15-1.63) |  |  |
| Yes | 9.53 (2.85-27.44) |  |  |
| **Underweight** |  | **27.77** | **<0.001** |
| No | 1.12 (0.89-1.42) |  |  |
| Yes | 2.36 (1.86-2.98) |  |  |
| **Anemia (hemoglobin level)** |  | **11.29** | **0.038** |
| No | 1.24 (0.91-1.69) |  |  |
| Mild | 0.68 (0.43-1.08) |  |  |
| Moderate | 1.96 (1.02-3.37) |  |  |
| Severe | 2.07 (0.28-13.73) |  |  |
| **Elevated blood lead level** |  | **2.16** | **0.228** |
| No | 1.29 (0.97-1.74) |  |  |
| Yes | 0.94 (0.61-1.45) |  |  |

### Multivariable logistic regression model

All factors significantly associated with the outcome in the chi-square analysis were included as independent variables in the binary logistic regression model. Table 3 presents the associated factors of child functional difficulty among Bangladeshi children aged 2 to 4 years. Multiple binary logistic regression revealed that male children (AOR = 1.78, 95% CI: 1.04–3.05) were significantly more likely to experience functional difficulty. There was a significant variance based on geographical region, with children residing in eastern region (AOR = 2.11, 95% CI: 1.12–3.97) showing higher odds of having functional difficulty compared to those living in northern region. Stunted children had significantly higher odds of functional difficulty than their non-stunted counterparts (AOR = 1.78, 95% CI: 1.03–3.06). Similarly, wasted children were more likely to experience functional difficulty than non-wasted children (AOR = 2.25, 95% CI: 1.24–4.08). Obese children had significantly 18.06 times higher odds of experiencing functional difficulty than their non-obese counterparts (AOR = 18.06, 95% CI: 1.89–171.84). Children with mild anemia had significantly lower odds of experiencing functional difficulty than those without anemia (AOR = 0.52, 95% CI: 0.29–0.95).

**Table 3:** Associated factors of child functional difficulty among children.

| **Indicators** | **Child functional difficulty** |  |  |  |
|  | **Unadjusted** |  | **Adjusted** |  |
|  | **UOR (95 % CI)** | **p-value** | **AOR (95 % CI)** | **p-value** |
|---|---|---|---|---|
| **Sex** |  |  |  |  |
| Female | **Reference** |  | **Reference** |  |
| Male | 1.41 (1.00-1.97) | 0.048 | **1.78 (1.04-3.05)** | **0.035** |
| **Geographical region** |  |  |  |  |
| South | 0.95 (0.56-1.59) | 0.840 | 1.16 (0.57-2.36) | 0.685 |
| East | 1.95 (1.25-3.04) | 0.003 | **2.11 (1.12-3.97)** | **0.021** |
| Middle | 1.24 (0.76-2.03) | 0.392 | 1.18 (0.55-2.57) | 0.659 |
| North | **Reference** |  | **Reference** |  |
| **Stunting** |  |  |  |  |
| No | **Reference** |  | **Reference** |  |
| Yes | 2.43 (1.71-3.46) | <0.001 | **1.78 (1.03-3.06)** | **0.037** |
| **Wasting** |  |  |  |  |
| No | **Reference** |  | **Reference** |  |
| Yes | 2.50 (1.71-3.66) | <0.001 | **2.25 (1.24-4.08)** | **0.008** |
| **Obesity** |  |  |  |  |
| No | **Reference** |  | **Reference** |  |
| Yes | 7.58 (2.08-27.60) | 0.002 | **18.06 (1.89-171.84)** | **0.012** |
| **Underweight** |  |  |  |  |
| No | **Reference** |  | **Reference** |  |
| Yes | 2.12 (1.52-2.97) | <0.001 | 1.11 (0.66-1.88) | 0.686 |
| **Anemia (hemoglobin level)** |  |  |  |  |
| No | **Reference** |  | **Reference** |  |
| Mild | 0.55 (0.31-0.96) | 0.036 | **0.52 (.29-0.95)** | **0.033** |
| Moderate | 1.59 (0.76-3.32) | 0.216 | 1.33 (0.59-3.00) | 0.486 |
| Severe | 1.68 (0.22-12.97) | 0.617 | 2.01 (0.25-16.08) | 0.513 |

***UOR, unadjusted odds ratio; CI, confidence interval; AOR, adjusted odds ratio; χ2, chi-square; The bolded estimates are statistically significant.***

The area under the receiver operating characteristic (ROC) curve was 0.6849, indicating that the model correctly predicted the higher functional difficulty among children aged 2 to 4 years in Bangladesh in approximately 68.49% of all possible subject pairs (Fig. 1).

**Fig. 1:**
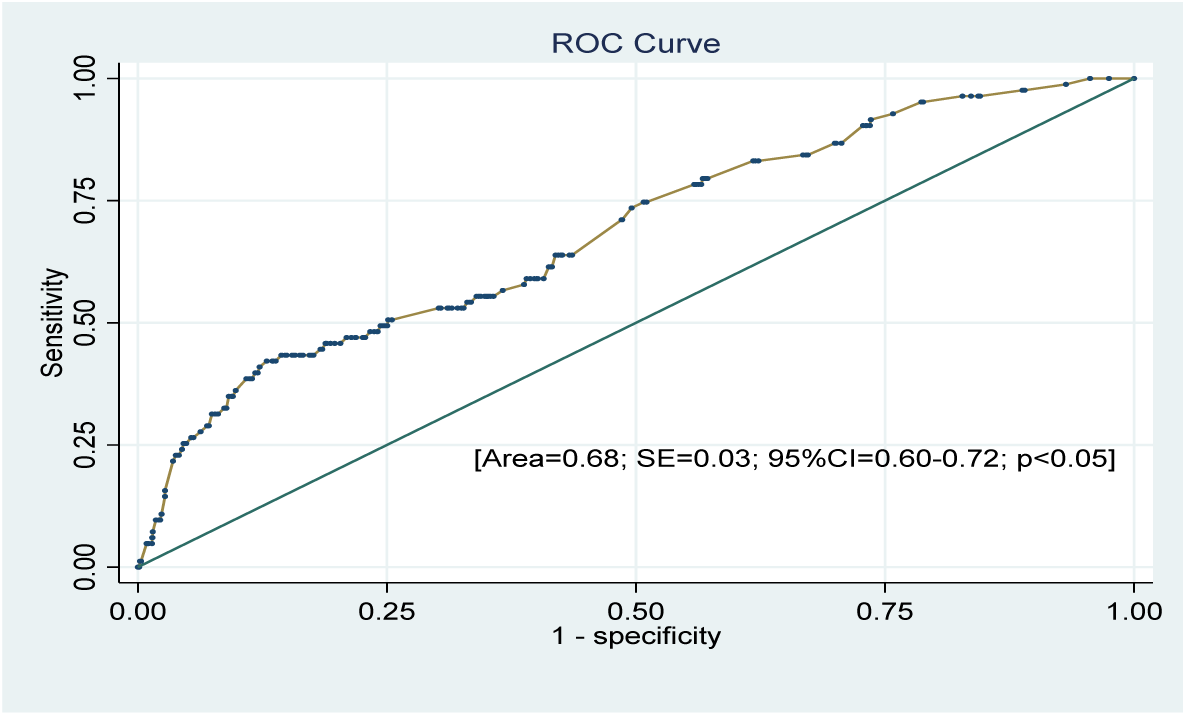
The ROC curve estimates the goodness of child functional difficulty.

### Decomposition analysis

The ECI for the child functional difficulty (CFD) was -0.0043, indicating that of CFD was disproportionately concentrated among poorer children (pro-poor inequality). Our analysis shows wealth status accounted for the largest share of the observed socio-economic inequality in CFDs (11.28%). Moreover, elevated blood lead level accounted for 1.61% of the observed pro-poor inequality in CFDs among children, while maternal education accounted for 1.21%. Children sex, mother’s functional difficulty, stunting, wasting, and underweight accounted for relatively small shares of the observed inequality. Overall, the included explanatory variables accounted for 10.88% of the observed inequality, while the residual component accounted for the remaining 89.12% (**Table 4**).

**Table 4.** Decomposition of Erreygers concentration index for socio-economic inequality in child functional difficulty among children in Bangladesh.

| **Study variables** | **Category** | **Elasticity** | **Concentration index** | **Contribution to overall CCI = -0.00430715** |  |
|  |  |  |  | **Absolute contribution** | **Percentage contribution** |
|---|---|---|---|---|---|
| **Sex** | Female | Reference |  |  |  |
|  | Male | 0.01559977 | -0.00370698 | -0.00005783 | 0.08490978 |
| **Subtotal** |  |  |  | **-0.00005783** | **0.08490978** |
| **Age (years)** | 2 | Reference |  |  |  |
|  | 3 | -0.00996298 | 0.00846271 | -0.00008431 | 0.12379921 |
|  | 4 | -0.00632597 | -0.01998767 | 0.00012644 | -0.18565566 |
| **Subtotal** |  |  |  | **0.00004213** | **-0.06185645** |
| **Mother's Education level** | Pre-primary or none | 0.00132308 | -0.35708391 | -0.00047245 | 0.69370569 |
|  | Primary | 0.00179739 | -0.24290605 | -0.0004366 | 0.64106233 |
|  | Secondary | Reference |  |  |  |
|  | Higher secondary | 0.00022777 | 0.36253375 | 0.00008257 | -0.12124541 |
| **Subtotal** |  |  |  | **-0.00082648** | **1.21352261** |
| **Mother's functional difficulty** | No | Reference |  |  |  |
|  | Yes | 0.00080933 | -0.06371862 | -0.00005157 | 0.07571986 |
| **Subtotal** |  |  |  | **-0.00005157** | **0.07571986** |
| **Ethnicity of household head** | Bengali | Reference |  |  |  |
|  | Other | -0.00038093 | -0.13617466 | 0.00005187 | -0.07616568 |
| **Subtotal** |  |  |  | **0.00005187** | **-0.07616568** |
| **Wealth index** | Poorest | 0.00551099 | -0.70759905 | -0.00389957 | 5.7257932 |
|  | Second | 0.00736799 | -0.3338568 | -0.00245985 | 3.61184 |
|  | Middle | Reference |  |  |  |
|  | Fourth | -0.00041401 | 0.47487463 | -0.0001966 | 0.28867189 |
|  | Richest | -0.00123057 | 0.9164772 | -0.00112779 | 1.6559553 |
| **Subtotal** |  |  |  | **-0.00768381** | **11.28226039** |
| **Residential area** | Urban | Reference |  |  |  |
|  | Rural | -0.00548027 | -0.11471568 | 0.00062867 | -0.92309012 |
| **Subtotal** |  |  |  | **0.00062867** | **-0.92309012** |
| **Geographical region** | South | Reference |  |  |  |
|  | East | 0.01213785 | 0.10182695 | 0.00123596 | -1.8147794 |
|  | Middle | 0.00419714 | 0.11851235 | 0.00049741 | -0.73035954 |
|  | North | -0.00111384 | -0.18942564 | 0.00021099 | -0.30980048 |
| **Subtotal** |  |  |  | **0.00194436** | **-2.85493942** |
| **Stunting** | No | Reference |  |  |  |
|  | Yes | 0.00421337 | -0.1294936 | -0.0005456 | 0.8011186 |
| **Subtotal** |  |  |  | **-0.0005456** | **0.8011186** |
| **Wasting** | No | Reference |  |  |  |
|  | Yes | 0.00512953 | -0.05882881 | -0.00030176 | 0.44308467 |
| **Subtotal** |  |  |  | **-0.00030176** | **0.44308467** |
| **Obesity** | No | Reference |  |  |  |
|  | Yes | 0.00056718 | 0.34966425 | 0.00019832 | -0.29119861 |
| **Subtotal** |  |  |  | **0.00019832** | **-0.29119861** |
| **Underweight** | No | Reference |  |  |  |
|  | Yes | 0.00114043 | -0.12157521 | -0.00013865 | 0.20357952 |
| **Subtotal** |  |  |  | **-0.00013865** | **0.20357952** |
| **Anemia (hemoglobin level)** | No | Reference |  |  |  |
|  | Mild | -0.00946388 | -0.05032755 | 0.00047629 | -0.69934939 |
|  | Moderate | 0.00108456 | -0.04707223 | -0.00005105 | 0.07496169 |
|  | Severe | 0.0000596 | 0.03844551 | 0.00000623 | -0.00336428 |
| **Subtotal** |  |  |  | **0.00043147** | **-0.62775198** |
| **Elevated blood lead level** | No | Reference |  |  |  |
|  | Yes | -0.00779038 | 0.14110663 | -0.00109927 | 1.614081 |
| **Subtotal** |  |  |  | **-0.00109927** | **1.614081** |
| **Explained CI** |  |  |  | **-0.00740815** | **10.88327417** |
| **Residual CI** |  |  |  | **0.003101** | **89.11672583** |

**Notes: CCI, Concentration indices; CI, Concentration index**

Fig. 2 shows the differences in child functional difficulty among children under five in Bangladesh using concentration curves. The concentration curve in both situations is above the line of equality (45° line); the distribution of child functional difficulty among children under five was found to be more concentrated in rural and urban poor households (pro-poor distribution) than in wealthy households.

**Fig. 2:**
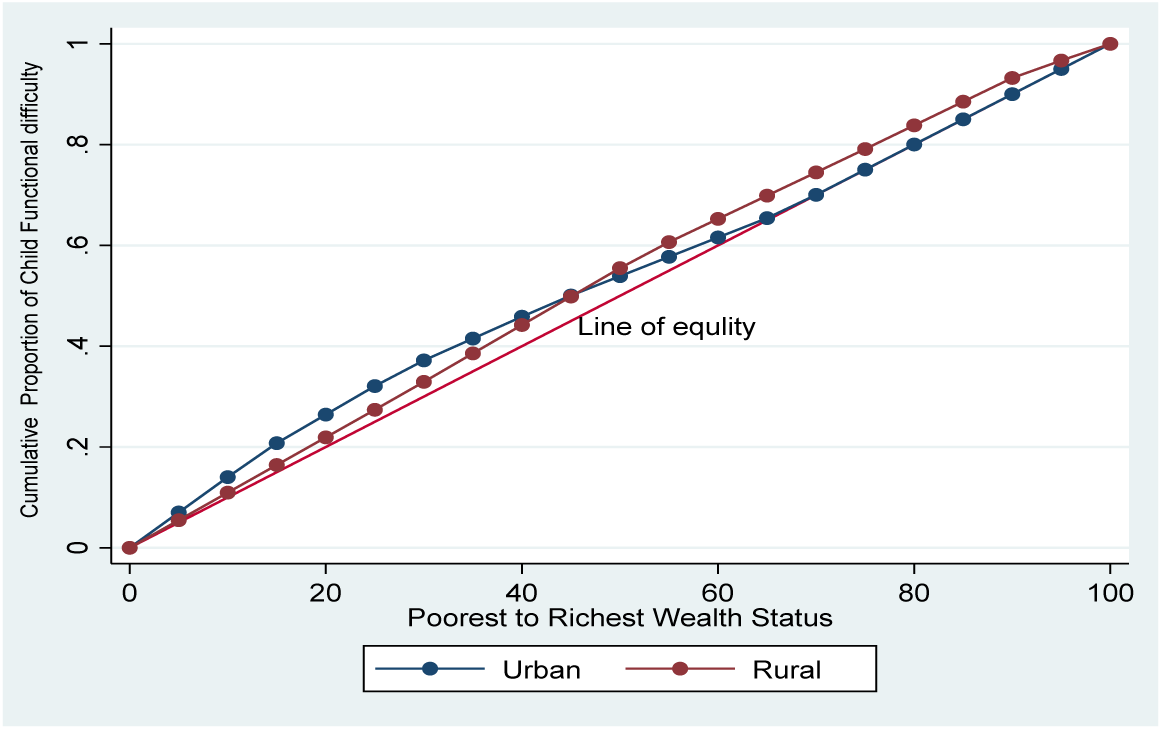
Concentration curves for inequalities in child functional difficulty among children in Bangladesh and its residential areas.

## Discussion

The present study found that the overall prevalence of child functional difficulty was 1.58%. This finding is broadly consistent with previous studies conducted in Bangladesh, with the observed prevalence being comparable to that reported in earlier studies [15] [16] [27]. These findings underscore the importance of early developmental screening, parental awareness, and timely support for children with functional difficulties.

Male children were more likely to experience functional difficulties than female children. This finding is consistent with previous research conducted in Bangladesh, which also reported a higher likelihood of functional difficulties among boys [27]. This difference may partly reflect sex-related biological and neurodevelopmental variations that influence susceptibility to certain developmental conditions [47]. Early identification through routine developmental screening and timely access to appropriate intervention services are essential to support children’s developmental outcomes.

Geographical region was significantly associated with child functional difficulty, suggesting variations in its distribution across different regions of Bangladesh. This finding is consistent with previous studies that have documented geographical disparities in childhood functional difficulties in the country [11][15]. Such disparities may be related to regional differences in socioeconomic conditions and access to healthcare services. These findings underscore the importance of equitable access to child healthcare services and early developmental screening across all regions of Bangladesh.

Stunted children were more likely to experience functional difficulties than their non-stunted counterparts. This finding is consistent with previous research in Bangladesh, which also reported a significant association between stunting and childhood functional difficulties [27]. This association may be related to the adverse effects of chronic undernutrition on physical growth and neurodevelopment, which may influence children’s cognitive, behavioural, and functional development [48][49]. These findings underscore the need to incorporate nutritional assessment into routine child health services and strengthen developmental screening to promote the early identification and appropriate management of children with functional difficulties. Wasted children were more likely to experience functional difficulties than their non-wasted counterparts. Acute undernutrition may be associated with impaired physical and motor development, as evidenced by a Bangladesh birth cohort study reporting significantly poorer fine and gross motor development among wasted children than their non-wasted peers [50]. Furthermore, the co-occurrence of wasting, underweight, and developmental delay suggests that nutritional deficiencies may be closely linked to developmental difficulties during early childhood [49]. These findings emphasize the importance of strengthening acute malnutrition screening, ensuring timely management of wasting, and providing appropriate nutritional support to reduce the risk of developmental and functional difficulties among young children.

Children with obesity were more likely to experience functional difficulties than those without obesity. Childhood obesity has been associated with motor and mental developmental delays, impaired motor coordination and physical performance, as well as poorer executive functioning, attention, and visuospatial performance, which may be relevant to children’s cognitive and functional abilities [51][52][53]. These findings highlight the importance of strengthening childhood obesity screening, promoting healthy dietary practices and regular physical activity, and integrating developmental assessment into routine child healthcare services.

Children with mild anemia had lower odds of functional difficulty than those without anemia. In the Bangladeshi context, where mild anemia is relatively common among young children [47], a modest reduction in hemoglobin levels may not necessarily be accompanied by substantial limitations in everyday functioning. Nevertheless, routine anemia screening, appropriate nutritional interventions, and regular monitoring of children’s growth and development remain essential to prevent the potential adverse consequences of anemia and promote healthy childhood development.

### Socioeconomic inequality in child functional difficulty

The concentration index reveals that poorer children aged 2–4 years’ experience a higher rate of functional difficulty. Our findings are consistent with findings from previous research [54], [55]. Poverty adversely affects the health of young children [56]. Poor housing conditions adversely affect birth outcomes [57]. A Chinese study shows that the high prevalence of developmental delay in children less than three years in poverty-stricken areas. Children who were living in poor families, facing a deprivation of learning materials and activities [13]. Additionally, poverty increases exposure to disability risk factors, including malnutrition, and poor healthcare.

The decomposition analysis showed that the factors included in the analysis accounted for 10.88% of the observed socio-economic inequality, while the residual component accounted for 89.12%. The decomposition result also reveals that the wealth status contributed to the increase in socioeconomic inequality in child functional difficulty during the survey period. Additionally, elevated blood lead level and maternal education had contributed to the increasing disparity of child functional difficulty. These findings indicate that these factors accounted for part of the observed socio-economic inequality in child functional difficulty, but their combined contribution was relatively small compared with the residual component. The large residual component indicates that most of the observed socio-economic inequality was not accounted for by the factors included in the decomposition analysis. Other unmeasured socio-economic or contextual characteristics may be relevant to the observed inequality, although their specific contributions cannot be determined from the present data. Specific programs are needed improving maternal educational attainment and strengthening social protection for socioeconomically disadvantaged households to reduce disparities associated with child functional difficulty.

### Strengths and limitations

The key strength of this study is the use of a large, nationally representative sample of children aged 2-4 years from the Bangladesh MICS 2025, with appropriate consideration of the complex survey design to ensure reliable population-level estimates. To our knowledge, this is the first national study in Bangladesh to assess socio-economic inequality in child functional difficulty. The decomposition analysis further quantified the extent to which the included characteristics accounted for the observed socio-economic inequality in child functional difficulty. These findings can help guide efforts to reduce inequities in child health services. Despite these strengths, this study has several limitations. First, the cross-sectional nature of MICS data and the child functional difficulty as the outcome limit temporal interpretation and preclude causal inference. Second, individual perceptions may vary, leading to differences in the assessment of children’s difficulties. As children aged 2–4 years cannot self-report, their difficulties are reported by caregivers, potentially introducing reporting bias [58]. Finally, the available data did not include some potentially relevant information, such as environmental causes, physical access to healthcare and other behavioral characteristics related to child functional difficulty. Moreover, a substantial proportion of the observed socio-economic inequality remained unexplained by the characteristics included in the decomposition analysis, indicating that other unmeasured socio-economic, contextual, or behavioral characteristics may also be relevant to the observed inequality. Future research should consider incorporating socioeconomic, demographic, and behavioral factors is needed to better understand the determinants and complexity of child functional difficulties.

## Conclusions

The present study reports the weighted prevalence of child functional difficulties was 1.58%. Child functional difficulty was associated with children residing in the eastern region, being male, having stunting, having wasting, and obesity. Child functional difficulty was disproportionately concentrated among poorer children, indicating pro-poor socio-economic inequality. The decomposition analysis showed that wealth status, elevated blood lead level, maternal education accounted for the largest shares of the observed inequality, although most of the inequality remained unexplained by the factors included in the analysis. Policies aimed at improving child nutritional status, strengthening early developmental screening, and ensuring equitable access to healthcare and support services, particularly for children from economically disadvantaged households, may help reduce the burden of functional difficulty in Bangladesh.

## Acknowledgements

The authors gratefully acknowledge UNICEF and the Bangladesh Bureau of Statistics (BBS) for conducting the nationwide MICS 2025 survey and making the data publicly available. The authors also sincerely thank the editor and anonymous reviewers for their valuable comments and suggestions, which helped improve the quality of the manuscript.

## Author’s Contributions

**UA and MAH** designed the study. **MAH** performed and validated the statistical analysis. **MAH** worked on the data interpretation.**UA, MAH, SA** and **MYA** drafted the original manuscript. **UA, MAH, SA and MYA** reviewed and edited the manuscript critically. **MAH** supervised the entire study.

## Data Availability Statement

All data used in this study are freely and publicly available without restriction from the UNICEF website (https://mics.unicef.org/surveys).

## References

[1] B. O. Olusanya et al., “Developmental disabilities among children younger than 5 years in 195 countries and territories, 1990–2016: a systematic analysis for the Global Burden of Disease Study 2016,” Lancet Glob. Heal., vol. 6, no. 10, pp. e1100–e1121, 2018.

[2] M. M. Black et al., “Early childhood development coming of age: science through the life course,” Lancet, vol. 389, no. 10064, pp. 77–90, 2017.

[3] P. R. Britto et al., “Nurturing care: promoting early childhood development,” Lancet, vol. 389, no. 10064, pp. 91–102, 2017.

[4] P. K. Maulik and G. L. Darmstadt, “Childhood disability in low-and middle-income countries: overview of screening, prevention, services, legislation, and epidemiology,” Pediatrics, vol. 120, no. Supplement_1, pp. S1–S55, 2007.

[5] S. Rajia, M. Sabiruzzaman, M. K. Islam, M. G. Hossain, and P. E. Lestrel, “Trends and future of maternal and child health in Bangladesh,” PLoS One, vol. 14, no. 3, p. e0211875, 2019.

[6] N. E. Reichman, H. Corman, and K. Noonan, “Impact of child disability on the family,” Matern. Child Health J., vol. 12, no. 6, pp. 679–683, 2008.

[7] M. Loeb, C. Cappa, R. Crialesi, and E. De Palma, “Measuring child functioning: the Unicef/Washington group module,” Salud Publica Mex., vol. 59, no. 4, pp. 485–487, 2017.

[8] I. Mactaggart, C. Cappa, H. Kuper, M. Loeb, and S. Polack, “Field testing a draft version of the UNICEF/Washington Group Module on child functioning and disability. Background, methodology and preliminary findings from Cameroon and India,” Alter. Eur. J. Disabil. Res., no. 10–4, pp. 345–360, 2016.

[9] S. Wallace, I. Mactaggart, L. M. Banks, S. Polack, and H. Kuper, “Association of anxiety and depression with physical and sensory functional difficulties in adults in five population-based surveys in low and middle-income countries,” PLoS One, vol. 15, no. 6, p. e0231563, 2020.

[10] B. O. Olusanya et al., “Global burden of childhood epilepsy, intellectual disability, and sensory impairments,” Pediatrics, vol. 146, no. 1, 2020.

[11] M. J. Habib, M. I. Hossain, I. Haq, M. I. H. Methun, and M. S. Sakib, “Prevalence of Child Functional Difficulties and Its Associated Factors in Bangladesh: An Application of Count Regression Model,” Biomed Res. Int., vol. 2022, no. 1, p. 6328522, 2022.

[12] M. B. Alam, S. J. Khanam, M. S. Rana, G. Khandaker, M. A. Kabir, and M. N. Khan, “Effects of disability on adverse health outcomes and anthropometric deficits among under-five children in South Asian countries: evidence from multiple indicator cluster surveys,” Lancet Reg. Heal. Asia, vol. 25, 2024.

[13] Q. W. Wei et al., “High prevalence of developmental delay among children under three years of age in poverty-stricken areas of China,” Public Health, vol. 129, no. 12, pp. 1610–1617, 2015.

[14] R. Mobarak, N. Z. Khan, S. Munir, S. S. Zaman, and H. McConachie, “Predictors of stress in mothers of children with cerebral palsy in Bangladesh,” J. Pediatr. Psychol., vol. 25, no. 6, pp. 427–433, 2000.

[15] S. R. Saha and M. M. H. Khan, “Risk factors for early childhood disability in Bangladesh: Evidence from Multiple Indicator Cluster Survey 2019,” PLoS One, vol. 16, no. 11, p. e0259532, 2021.

[16] M. F. Yesmin, M. R. K. Chowdhury, F. A. Bornee, M. Kader, M. N. I. Mondal, and M. Hossain, “Urban-rural difference in factors associated with childhood functional difficulty in Bangladesh: a cross-sectional study. Front Public Health. 2023; 11: 1270853,” 2023.

[17] M. K. Sahoo, H. Biswas, and S. K. Padhy, “Psychological co-morbidity in children with specific learning disorders,” J. Fam. Med. Prim. care, vol. 4, no. 1, p. 21, 2015.

[18] D. Mont, “Measuring health and disability,” Lancet, vol. 369, no. 9573, pp. 1658–1663, 2007.

[19] N. Sahril, N. A. Ahmad, I. B. Idris, R. Sooryanarayana, and M. A. Abd Razak, “Factors associated with mental health problems among Malaysian children: a large population-based study,” Children, vol. 8, no. 2, p. 119, 2021.

[20] W. P. Witt, A. W. Riley, and M. J. Coiro, “Childhood functional status, family stressors, and psychosocial adjustment among school-aged children with disabilities in the United States,” Arch. Pediatr. Adolesc. Med., vol. 157, no. 7, pp. 687–695, 2003.

[21] E. Emerson and G. Llewellyn, “The exposure of children with and without disabilities to violent parental discipline: Cross-sectional surveys in 17 middle-and low-income countries,” Child Abuse Negl., vol. 111, p. 104773, 2021.

[22] E. Quansah, L. A. Ohene, L. Norman, M. O. Mireku, and T. K. Karikari, “Social factors influencing child health in Ghana,” PLoS One, vol. 11, no. 1, p. e0145401, 2016.

[23] E. J. N. Haworth et al., “Prenatal and perinatal risk factors for disability in a rural Nepali birth cohort,” BMJ Glob. Heal., vol. 2, no. 3, p. e000312, 2017.

[24] L. D. Ahulu, A. A. Gyasi-Gyamerah, and A. Anum, “Predicting risk and protective factors of generalized anxiety disorder: a comparative study among adolescents in Ghana,” Int. J. Adolesc. Youth, vol. 25, no. 1, pp. 574–584, 2020.

[25] S. Wark, “Does intellectual disability research consider the potential impact of geographic location?,” J. Intellect. Dev. Disabil., vol. 43, no. 3, pp. 362–369, 2018.

[26] P. E. Emerson and P. G. Llewellyn, “The association between household wealth and the prevalence of child disability and specific functional limitations: analysis of nationally representative cross-sectional surveys in 40 low-and middle-income countries,” Disabil. Health J., vol. 15, no. 4, p. 101364, 2022.

[27] A. Anjum, T. Ahammed, M. M. Hasan, M. A. B. Chowdhury, and M. J. Uddin, “Mother’s functional difficulty is affecting the child functioning: Findings from a nationally representative MICS 2019 cross-sectional survey in Bangladesh,” Heal. Sci. Reports, vol. 6, no. 1, p. e1023, 2023.

[28] M. M. Rahman, M. I. Alam, and M. Mansur, “Functional difficulty among young children in Bangladesh: An analysis of nationally representative data,” PLoS One, vol. 19, no. 3, p. e0300403, 2024.

[29] N. Parvin, M. Rahman, M. J. Islam, S. E. Haque, P. Sarkar, and M. N. I. Mondal, “Socioeconomic inequalities in the continuum of care across women’s reproductive life cycle in Bangladesh,” Sci. Rep., vol. 12, no. 1, p. 15618, 2022, doi: 10.1038/s41598-022-19888-w.

[30] Bangladesh Bureau of Statistics (BBS) and UNICEF Bangladesh, “Progotir Pathey, Bangladesh Multiple Indicator Cluster Survey 2025, Survey Findings Report.,” Dhaka, Bangladesh, 2026.

[31] S. Khan and A. Hancioglu, “Multiple indicator cluster surveys: delivering robust data on children and women across the globe,” Stud. Fam. Plann., vol. 50, no. 3, pp. 279–286, 2019.

[32] E. Von Elm, D. G. Altman, M. Egger, S. J. Pocock, P. C. Gøtzsche, and J. P. Vandenbroucke, “The Strengthening the Reporting of Observational Studies in Epidemiology (STROBE) statement: guidelines for reporting observational studies,” Lancet, vol. 370, no. 9596, pp. 1453–1457, 2007.

[33] W. H. Organization, “Haemoglobin concentrations for the diagnosis of anaemia and assessment of severity. 2011,” 2015.

[34] UNICEF, “Module on Child Functioning: Tabulation Plan,” Narrat. Syntax. UNICEF, 2017.

[35] World Health Organization, “WHO child growth standards : length/height-for-age, weight-for-age, weight-for-length, weight-for-height and body mass index-for-age : methods and development,” 2006, [Online]. Available: https://apps.who.int/iris/handle/10665/43413

[36] R. Hassan, A. H. B. Konok, T. Akter, M. Ali, M. R. Amin, and S. Saha, “Lead Exposure and Nutritional Status Among Bangladeshi Children: An Analysis Based on Bangladesh Multiple Indicator Cluster Survey,” Foods, vol. 15, no. 21, p. 3911, 2026.

[37] A. Wagstaff, O. O’Donnell, E. Van Doorslaer, and M. Lindelow, Analyzing health equity using household survey data: a guide to techniques and their implementation. World Bank Publications, 2007.

[38] A. Wagstaff, “The bounds of the concentration index when the variable of interest is binary, with an application to immunization inequality,” Health Econ., vol. 14, no. 4, pp. 429–432, 2005.

[39] G. Erreygers, “Correcting the concentration index,” J. Health Econ., vol. 28, no. 2, pp. 504–515, 2009.

[40] O. O’Donnell, S. O’Neill, T. Van Ourti, and B. Walsh, “Conindex: estimation of concentration indices,” Stata J., vol. 16, no. 1, pp. 112–138, 2016.

[41] B. Jann, “Estimating Lorenz and concentration curves,” Stata J., vol. 16, no. 4, pp. 837– 866, 2016.

[42] O. Alaba and L. Chola, “Socioeconomic inequalities in adult obesity prevalence in South Africa: a decomposition analysis,” Int. J. Environ. Res. Public Health, vol. 11, no. 3, pp. 3387–3406, 2014.

[43] G. Erreygers and R. Kessels, “Regression-based decompositions of rank-dependent indicators of socioeconomic inequality of health,” 2013.

[44] A. Wagstaff, E. Van Doorslaer, and N. Watanabe, “On decomposing the causes of health sector inequalities with an application to malnutrition inequalities in Vietnam,” J. Econom., vol. 112, no. 1, pp. 207–223, 2003.

[45] A. Joudi, K. Sargeran, and H. Hessari, “Decomposing socio-economic inequalities in edentulism among community-dwelling older adults in a socially diverse metropolitan by using the Erreygers concentration index,” BMC Geriatr., vol. 26, no. 1, p. 493, 2026.

[46] A. R. Sarker, “Investigating inequality of childhood obesity in Bangladesh: a decomposition analysis,” BMC Nutr., vol. 11, no. 1, p. 164, 2025.

[47] A. Yusuf et al., “Factors influencing childhood anaemia in Bangladesh: a two level logistic regression analysis,” BMC Pediatr., vol. 19, no. 1, p. 213, 2019.

[48] J. M. Perkins, R. Kim, A. Krishna, M. McGovern, V. M. Aguayo, and S. V Subramanian, “Understanding the association between stunting and child development in low-and middle-income countries: Next steps for research and intervention,” Soc. Sci. Med., vol. 193, pp. 101–109, 2017.

[49] A. Kirolos et al., “Neurodevelopmental, cognitive, behavioural and mental health impairments following childhood malnutrition: a systematic review,” BMJ Glob. Heal., vol. 7, no. 7, p. e009330, 2022.

[50] B. Nahar et al., “Early childhood development and stunting: Findings from the MAL-ED birth cohort study in Bangladesh,” Matern. Child Nutr., vol. 16, no. 1, p. e12864, 2020.

[51] W. M. A. Barros et al., “Effects of overweight/obesity on motor performance in children: a systematic review,” Front. Endocrinol. (Lausanne)., vol. 12, p. 759165, 2022.

[52] J. Liang, B. E. Matheson, W. H. Kaye, and K. N. Boutelle, “Neurocognitive correlates of obesity and obesity-related behaviors in children and adolescents,” Int. J. Obes., vol. 38, no. 4, pp. 494–506, 2014.

[53] R. Cataldo, J. Huang, R. Calixte, A. T. Wong, J. Bianchi-Hayes, and S. Pati, “Effects of overweight and obesity on motor and mental development in infants and toddlers,” Pediatr. Obes., vol. 11, no. 5, pp. 389–396, 2016.

[54] M. F. Yesmin, et al., “Urban–rural difference in factors associated with childhood functional difficulty in Bangladesh: a cross-sectional study,” Front. Public Heal., vol. 11, p. 1270853, 2023.

[55] T. T. Ahmed and N. Sadik, “Wealth-based inequalities in early childhood development (ECD) outcomes in Bangladesh: A decomposition analysis using MICS 2019,” PLOS Glob. Public Heal., vol. 5, no. 7, p. e0004774, 2025.

[56] R. P.-S. Gupta, M. L. de Wit, and D. McKeown, “The impact of poverty on the current and future health status of children,” Paediatr. Child Health, vol. 12, no. 8, pp. 667–672, 2007.

[57] T. Hajdu, G. Kertesi, and B. Szabó, “Poor housing quality and the health of newborns and young children,” Sci. Rep., vol. 14, no. 1, p. 12890, 2024.

[58] S. Thompson, “Disability prevalence and trends,” 2017.

